# Patient-Reported Listening Needs, Audiometry, Age, and Sex Among Hearing Aid Candidates in France

**DOI:** 10.64898/2026.12.08.26369953

**Authors:** Perrine Morvan, Marta Campi, Gareth W. Peters, Hung Thai-Van

## Abstract

**Importance:** Hearing aid fitting is planned mainly from the audiogram, yet patients seek help for specific listening situations. Whether audiometry predicts these situations is unknown.

**Objective:** To quantify how much audiometric thresholds, speech-in-noise performance, age, and sex explain the listening needs patients prioritize on the Client Oriented Scale of Improvement (COSI), and, secondarily, whether low income is associated with these needs.

**Design, Setting, and Participants:** Cross-sectional study of routinely collected data from 780 audiology centers of a national hearing care provider in France, September 2020 to December 2022. Participants were adults aged 18 to 99 years with symmetrical hearing thresholds, seeking hearing aids for the first time, with complete audiometric and COSI data.

**Exposures:** Pure-tone average (PTA), speech-in-noise signal-to-noise ratio (SNR), age, sex, and enrollment in means-tested health coverage.

**Main Outcomes and Measures:** First-ranked COSI need, classified from free text into standard categories with a validated language model; diversity of needs by degree of hearing loss (normalized entropy).

**Results:** Among 91,287 participants (44,525 [48.8%] female; mean [SD] age, 72.1 [11.8] years; mean [SD] PTA, 42.9 [11.2] dB HL), the most frequent first-ranked needs were group conversation in noise (22.7%), one-to-one conversation in quiet (19.0%), and television or radio (12.0%); 22.5% of needs fell outside the standard categories. A model with PTA, SNR, age, and sex reached a cross-validated macro area under the curve of 0.59 (age and sex alone, 0.57; audiometry alone, 0.55). From 30 to 60 dB HL, the probability of choosing one-to-one conversation in quiet rose by about 10 percentage points. Need heterogeneity was similar from mild to severe hearing loss (normalized entropy, 0.86 to 0.87). Women more often prioritized feeling embarrassed and unfamiliar speakers on the phone; men, group conversation in noise. Independently of age, sex, and audiometry, the 2341 participants with means-tested coverage less often prioritized group conversation in noise (difference, −6.2 percentage points; 95% CI, −7.8 to −4.7).

**Conclusions and Relevance:** In this study, the audiogram shifted the average need profile but did not identify individual needs. Systematic use of patient-reported outcome measures may help tailor rehabilitation at every degree of hearing loss.

**Key Points:** *Question:* To what extent do pure-tone audiometry, speech-in-noise performance, age, and sex explain the listening needs that adults prioritise when they seek hearing aids?

*Findings:* In this cross-sectional study of 91,287 first-time hearing aid candidates in France, audiometry, age, and sex together barely predicted a patient’s first-ranked need (cross-validated area under the curve, 0.59), and age and sex carried more information than audiometry. Need profiles shifted with hearing loss severity, but remained similarly heterogeneous across degrees of hearing loss.

*Meaning:* The audiogram cannot stand in for asking patients what they need; patient-reported outcome measures should be part of routine hearing care at every degree of hearing loss.

## Introduction

Hearing loss (HL) affects 1.5 billion people worldwide, ^1^ and its prevalence rises with population ageing. ^2–4^ In France, more than half of adults aged 65 years and older have HL, ^5^ and the prevalence exceeds 60% among those aged 71 to 75 years.^6^ Untreated HL is associated with depression, ^7–9^ social isolation, ^10–12^ and dementia,^13–15^ and carries a large economic cost.^16,17^

Clinical assessment relies on pure-tone audiometry, summarised by the pure-tone average (PTA) of thresholds at 500, 1000, 2000, and 4000 Hz, and on speech tests in quiet and in noise. ^18^ These measures describe auditory function but not the communication difficulties, emotional burden, and participation restrictions that patients experience in daily life. ^19–22^ The World Health Organization and audiology practice standards therefore recommend patient-centred care supported by patient-reported outcome measures (PROMs). ^23,24^ PROMs make patients’ priorities explicit and improve communication between patients and clinicians, ^25,26^ and they are well established in oncology and musculoskeletal care. ^27,28^

In audiology, the Client Oriented Scale of Improvement (COSI) asks patients to name, in their own words, up to 5 listening situations in which they want to hear better.^29,30^ It is widely used in hearing aid fitting and has been implemented nationally in Belgium. ^31^ Its open format captures priorities as patients express them, but free-text answers must be coded into categories before analysis, which has restricted studies to small samples. Transformer language models now make it possible to classify such text reliably at the scale of a national population.^32,33^

Whether the needs that patients name can be anticipated from routine clinical data is a practical question for hearing care. Self-reported difficulties depend not only on hearing sensitivity but also on personality, expectations, and cognitive factors, ^19,20,34^ and the emotional and social burden of HL differs between women and men. ^35,36^ If the audiogram, age, and sex largely determined which situations patients prioritise, the COSI would add little to routine assessment. If they did not, asking patients what they need is indispensable to personalised rehabilitation, at every degree of HL. To our knowledge, this question has not been addressed in a large population.

We used routinely collected data from a national network of audiology centres to quantify how well PTA, speech-in-noise performance, age, and sex predict the first-ranked COSI need of first-time hearing aid (HA) candidates, and to describe how the profile and the diversity of needs vary with the degree of HL. As a secondary aim, we examined whether low income, measured by enrolment in means-tested health coverage, was associated with the first-ranked need independently of age, sex, and audiometry.

## Methods

### Study Design, Setting, and Data Source

This cross-sectional study used pseudonymised records collected between September 1, 2020, and December 31, 2022, in 780 audiology centres of Amplifon France. The study received a favorable opinion from the Comité Éthique et Scientifique pour les Recherches, les Études et les Évaluations dans le domaine de la Santé (CESREES) on November 16, 2023, and the French data protection authority (Commission Nationale de l’Informatique et des Libertés) authorized the processing on April 5, 2024 (Data Sharing Statement, Supplement 2). Individual informed consent was waived because the study used pseudonymized routinely collected data, in accordance with French regulations on research using health data. Patients could object to the use of their data. The study follows the Reporting of Studies Conducted Using Observational Routinely Collected Data (RECORD) guideline, an extension of STROBE (eTable 11 in Supplement 1).^37^

### Participants

We included adults aged 18 to 99 years seeking HAs for the first time, with symmetrical hearing thresholds (interaural PTA difference less than 15 dB),^38^ a completed first COSI item, a recorded PTA, and a speech-in-noise result with a SNR between −10 and +20 dB. The selection is detailed in eFigure 1 in Supplement 1. Sex was recorded in the provider database as female or male; we report it following the Sex and Gender Equity in Research guidelines. ^39^ Data on race and ethnicity were not collected, as French law restricts the collection of such data.^40^

### Audiometric Measures

PTA was the mean of air-conduction thresholds of the left ear at 500, 1000, 2000, and 4000 Hz (hearing was symmetrical by inclusion) and was classified according to the American Speech-Language-Hearing Association categories.^41^ Speech-in-noise performance was the SNR for 50% recognition in the French speech-in-noise test.^42^ The speech reception threshold in quiet (SRT)^43^ was missing for 41,692 participants (45.7%) and was therefore analysed in a sensitivity analysis only.

### Outcome: COSI Needs

At the first appointment, patients described up to 5 situations in which they wanted to hear better, ranked by importance. Free-text responses were classified into the 16 standard categories of Dillon et al^30^ (eTable 1 in Supplement 1) with CamemBERT, a transformer language model for French,^32,33^ fine-tuned on a random 1% sample of responses labelled by an audiologist. Agreement with expert review was 93% in an independent random sample of 3% of classified responses (eMethods 2 in Supplement 1). The classifier assigned almost no responses to the 8 least frequent categories (at most 10 of 302,204 classified responses each), so the analysed needs fell into 8 standard categories and Other. The primary outcome was the first-ranked need; needs ranked second and third were used in a sensitivity analysis.

### Statistical Analysis

We modelled the first-ranked need with multinomial logistic regression, with Other as the reference category. Continuous predictors entered as natural cubic splines (4 degrees of freedom for age and PTA, 3 for SNR). We compared 4 nested models: age and sex (M0); PTA and SNR (M1); age, sex, PTA, and SNR (M2); and M2 plus interactions of sex with age and PTA (M3). Blocks of predictors were tested with likelihood ratio tests, and model fit was summarised with the McFadden pseudo-R^2^.^44^ Because statistical significance is uninformative at this sample size, we focused on how well each model predicts the need of an individual patient, using stratified 5-fold cross-validation: multiclass log-loss, accuracy, and the macro-averaged one-vs-rest area under the receiver operating characteristic curve (AUC), where 0.5 indicates chance. We also report the one-vs-rest AUC for each need. An AUC of 0.70 or more was considered clinically useful^45^.

To convey effect sizes, we computed predicted probabilities of each need from M3 across PTA and age, separately for women and men, with other covariates at their median (for PTA curves, SNR was set to its expected value given PTA). We report differences in percentage points between PTA 30 and 60 dB HL, age 60 and 80 years, and women and men. Confidence intervals were obtained from 1000 draws of the model coefficients from their asymptotic normal distribution.

Heterogeneity of needs within each degree of HL was measured by the normalised Shannon entropy of the first-ranked need distribution, ^46^ which ranges from 0 (all patients report the same need) to 1 (needs equally distributed), with 95% CIs from 2000 multinomial bootstrap samples. Severe and profound HL were merged (n = 920).

Sensitivity analyses (1) excluded Other from the outcome; (2) modelled any mention of each need among the first 3 ranks with one logistic regression per need, with Benjamini-Hochberg correction across needs; ^47^ (3) added SRT in participants with SRT available, comparing them with participants without SRT; and (4) replaced the left-ear PTA with the mean of both ears and with the better ear. Analyses used Python 3.12 with statsmodels 0.14 and scikit-learn 1.7; tests were 2-sided. Code is available at https://github.com/mcampi111/COSI.

### Socioeconomic Status

As an indicator of low income, we used enrolment in the French means-tested complementary health coverage (Complémentaire santé solidaire, formerly CMU-C), recorded in the provider database and linked to the analysis sample by patient identifier. Patients enrolled in both this coverage and the state medical aid scheme (Aide médicale d’État) were classified with the means-tested group; patients enrolled in the state medical aid scheme only were excluded from this analysis. All other patients formed the comparison group. We added coverage status to the multinomial model of the first-ranked need in 3 nested adjustments (none; age and sex; age, sex, PTA, and SNR), tested it with likelihood ratio tests, and computed standardised (g-computation) differences in the probability of each need between groups, with CIs from 1000 coefficient draws. Because enrolment may cluster in some centres, we compared patients within the same centre with per-need logistic regressions including the centre means of all covariates (Mundlak approach), with SEs clustered by centre.^48^ Sensitivity analyses used exact standardisation of the comparison group to the 5-year age band, sex, and degree of HL of the means-tested group (500 bootstrap samples), and any mention of each need among the first 3 ranks.

## Results

### Participants and Needs

Of 190,213 patients with COSI records, 91,287 met the inclusion criteria (eFigure 1 in Supplement 1); they provided 222,701 ranked needs (91,287 first-ranked, 88,026 second-ranked, 43,388 third-ranked). Participants had a mean (SD) age of 72.1 (11.8) years and 44,525 (48.8%) were female (Table 1). Mean (SD) PTA was 42.9 (11.2) dB HL; 33,924 (37.2%) had mild and 40,749 (44.6%) moderate HL.

**Table 1:** Characteristics of Participants.

| Characteristic | Overall (n = 91,287) | Female (n = 44,525) | Male (n = 46,762) |
|---|---|---|---|
| Age, mean (SD), y | 72.1 (11.8) | 72.9 (12.6) | 71.3 (11.0) |
| PTA, mean (SD), dB HL | 42.9 (11.2) | 42.5 (11.1) | 43.2 (11.3) |
| SNR, mean (SD), dB | 4.2 (3.7) | 4.1 (3.7) | 4.4 (3.7) |
| SRT, mean (SD), dB<sup>a</sup> | 45.3 (11.4) | 46.4 (11.2) | 44.3 (11.5) |
| Degree of hearing loss, No. (%)<sup>b</sup> |  |  |  |
| PTA ≤15 dB HL | 667 (0.7) | 421 (0.9) | 246 (0.5) |
| Slight (16 to 25) | 4597 (5.0) | 2362 (5.3) | 2235 (4.8) |
| Mild (26 to 40) | 33,924 (37.2) | 16,631 (37.4) | 17,293 (37.0) |
| Moderate (41 to 55) | 40,749 (44.6) | 20,081 (45.1) | 20,668 (44.2) |
| Moderately severe (56 to 70) | 10,430 (11.4) | 4658 (10.5) | 5772 (12.3) |
| Severe or profound (>70) | 920 (1.0) | 372 (0.8) | 548 (1.2) |
| First-ranked COSI need, No. (%) |  |  |  |
| Group conversation in noise | 20,711 (22.7) | 9121 (20.5) | 11,590 (24.8) |
| One-to-one conversation in quiet | 17,335 (19.0) | 8023 (18.0) | 9312 (19.9) |
| Television or radio at normal volume | 10,929 (12.0) | 5575 (12.5) | 5354 (11.4) |
| Feeling embarrassed or stupid | 8902 (9.8) | 4843 (10.9) | 4059 (8.7) |
| Group conversation in quiet | 6592 (7.2) | 3414 (7.7) | 3178 (6.8) |
| Church or meeting | 4163 (4.6) | 1893 (4.3) | 2270 (4.9) |
| Unfamiliar speaker on the phone | 1271 (1.4) | 873 (2.0) | 398 (0.9) |
| Increased social contact | 863 (0.9) | 427 (1.0) | 436 (0.9) |
| Other (outside standard categories) | 20,521 (22.5) | 10,356 (23.3) | 10,165 (21.7) |

Abbreviations: COSI, Client Oriented Scale of Improvement; HL, Hearing Loss; PTA, pure-tone average at 500, 1000, 2000, and 4000 Hz; SNR, signal-to-noise ratio for 50% recognition in noise; SRT, speech reception threshold in quiet.
<sup>a</sup> Available for 49,595 participants (54.3%).
<sup>b</sup> American Speech-Language-Hearing Association categories.<sup>41</sup>

The most frequent first-ranked needs were group conversation in noise (20,711 [22.7%]), one-to-one conversation in quiet (17,335 [19.0%]), and television or radio at normal volume (10,929 [12.0%]); 8,902 participants (9.8%) ranked feeling embarrassed or stupid first. A total of 20,521 first-ranked needs (22.5%) fell outside the standard categories (Other).

### Heterogeneity of Needs by Degree of Hearing Loss

The need profile changed with severity (Figure 1; eTables 2 and 7 in Supplement 1): one-to-one conversation in quiet rose from 10.7% in slight to 28.7% in severe or profound HL, and group conversation in noise fell from 27.9% to 16.2% (Cramér V, 0.07). Heterogeneity did not decrease with severity: normalised entropy was 0.81 (95% CI, 0.80 to 0.82) in slight, 0.86 to 0.87 from mild to moderately severe, and 0.86 (95% CI, 0.83 to 0.87) in severe or profound HL. Needs outside the standard categories were most frequent in participants with PTA of 15 dB HL or better (40.0%) and slight HL (31.6%).

**Figure 1:**
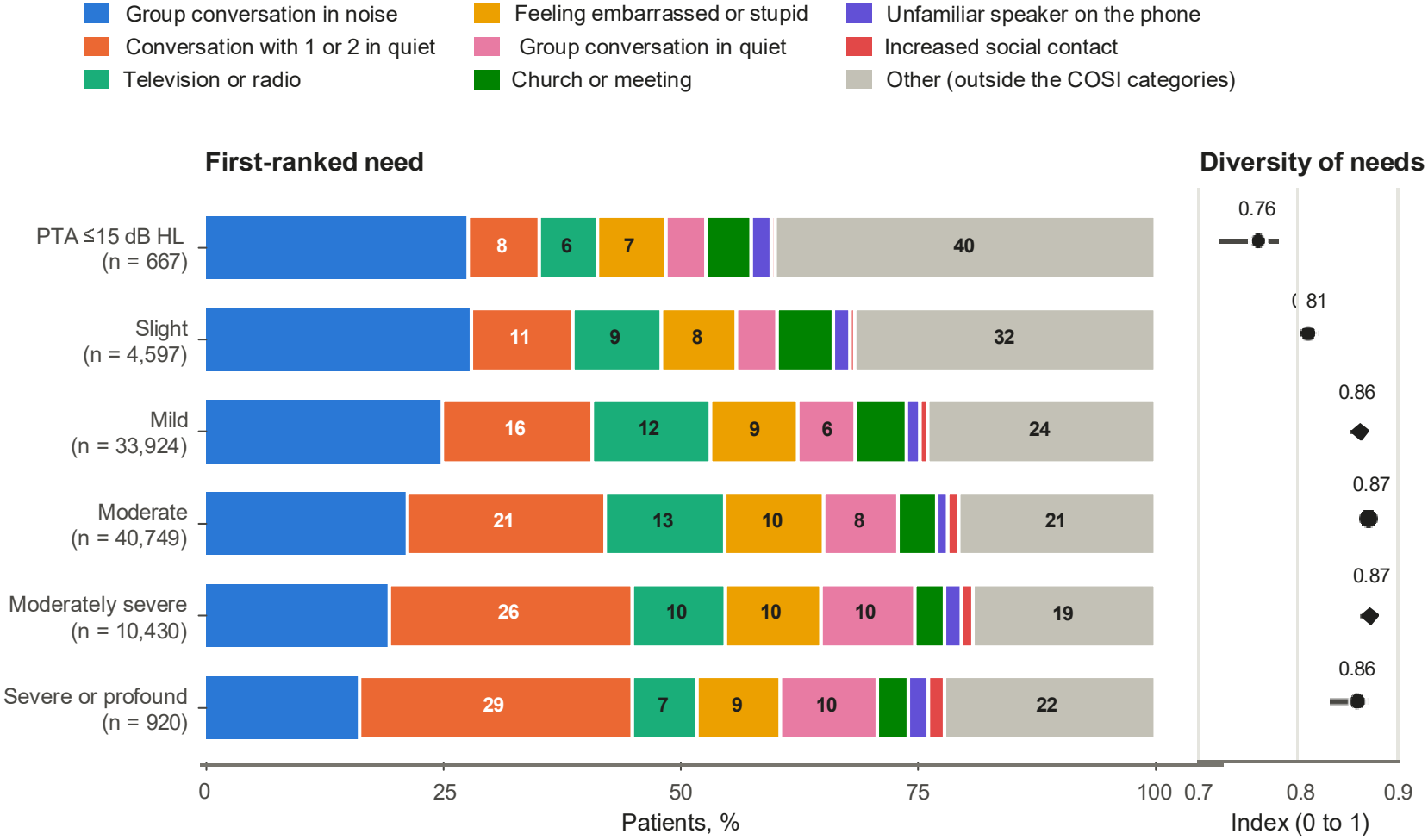
First-Ranked Need and Diversity of Needs by Degree of Hearing Loss. Left, distribution of the first-ranked Client Oriented Scale of Improvement (COSI) need, in percentage of participants (values shown for segments of 6% or more). Right, diversity of needs measured by the normalised entropy of the need distribution, with 95% CI from 2000 bootstrap samples (0, all patients report the same need; 1, needs equally distributed). Degrees of hearing loss follow the American Speech-Language-Hearing Association categories; severe and profound hearing loss are merged. Counts are given in eTable 2 and entropy values in eTable 7 in Supplement 1. PTA indicates pure-tone average.

### How Well Audiometry, Age, and Sex Predict the First-Ranked Need

All predictors were associated with the first-ranked need (audiometry given age and sex: χ^2^_56_ = 1960.3; age and sex given audiometry: χ^2^_40_ = 3732.5; sex: χ^2^_8_ = 590.8; all P < .001), but jointly they predicted little (Figure 2; eTable 5 in Supplement 1). The model with age, sex, PTA, and SNR had a McFadden pseudo-*R*^2^ of 0.019 and a cross-validated macro AUC of 0.59; it identified the first-ranked need correctly for 25.4% of participants, compared with 22.7% when always predicting the most frequent need. Age and sex alone (AUC, 0.57) were more informative than audiometry alone (AUC, 0.55): of the improvement in log-likelihood of the full model over the null model, 57% was attributable to age and sex only and 30% to audiometry only (eTable 4 in Supplement 1). Audiometry contributed most for one-to-one conversation in quiet and group conversation in quiet (AUC with audiometry alone, 0.58 and 0.57); church or meeting (AUC, 0.68) and unfamiliar speakers on the phone (AUC, 0.62) were explained mostly by age and sex; and no model predicted feeling embarrassed (AUC, 0.55).

**Figure 2:**
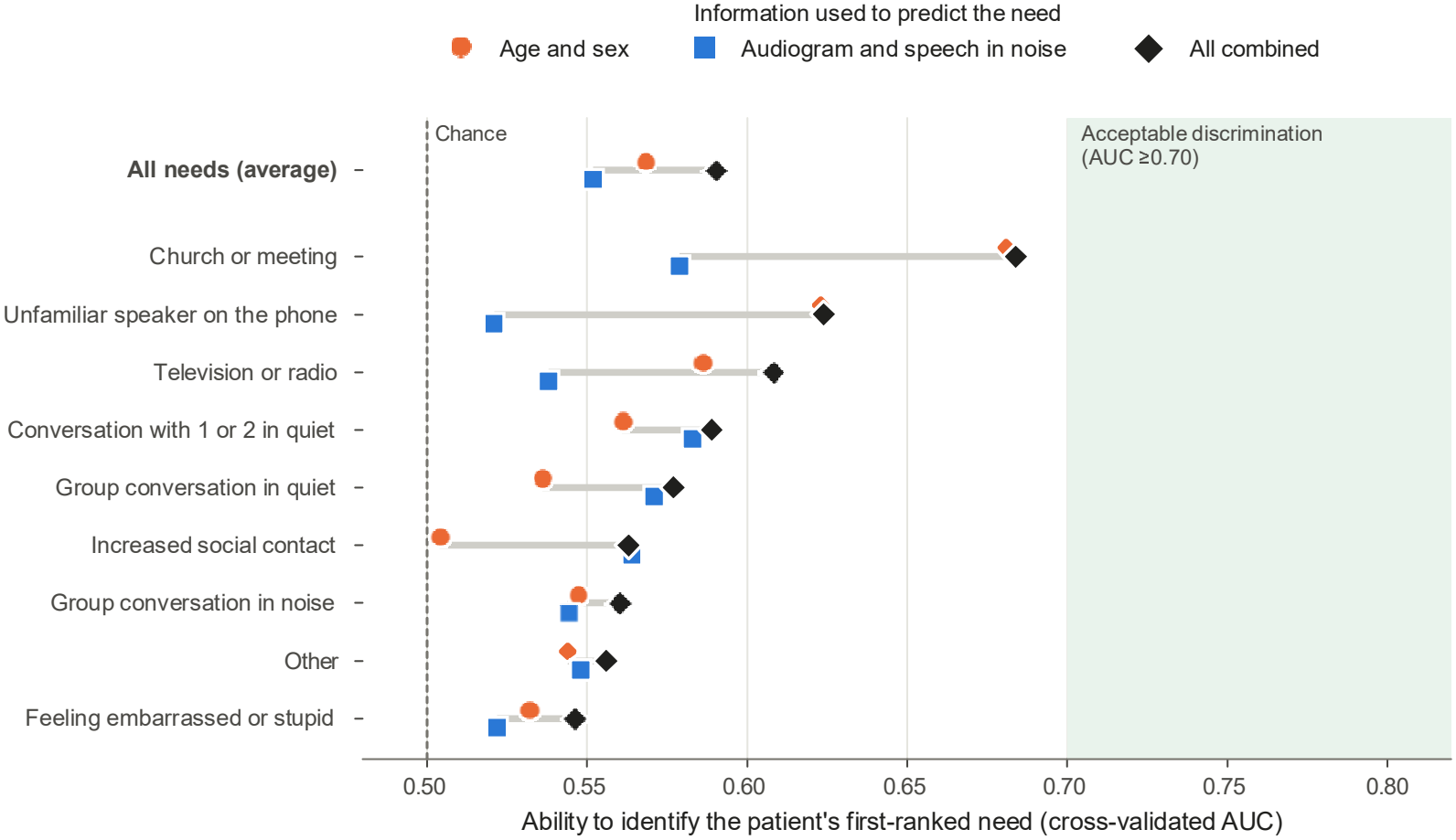
Ability of Age and Sex, Audiometry, and Both Combined to Identify the First-Ranked Need. One-vs-rest area under the receiver operating characteristic curve (AUC) from multinomial logistic regression models evaluated by 5-fold cross-validation (n = 91,287). Age and sex: age (natural spline) and sex. Audiogram and speech in noise: pure-tone average and speech-in-noise signal-to-noise ratio (natural splines). All combined: both sets of predictors. The dashed line marks chance (AUC, 0.50); the shaded area marks AUC of 0.70 or more, conventionally considered acceptable discrimination. The top row is the macro average over needs. Values are given in eTable 5 in Supplement 1.

### Effect Sizes

At the population level, audiometry shifted the need profile (Figure 3; eFigure 2 and eTable 6 in Supplement 1). From PTA 30 to 60 dB HL, the predicted probability of one-to-one conversation in quiet increased by 10.7 percentage points (95% CI, 9.5 to 12.1) in women and 9.9 (95% CI, 8.9 to 11.2) in men, and that of group conversation in quiet by 4.4 (95% CI, 3.6 to 5.3) and 4.3 (95% CI, 3.5 to 5.0). The probability of group conversation in noise decreased by 6.0 (95% CI, 4.8 to 7.3) and 7.5 (95% CI, 6.4 to 8.8) percentage points, and that of television or radio by 7.6 and 3.4 (eTable 6 in Supplement 1).

**Figure 3:**
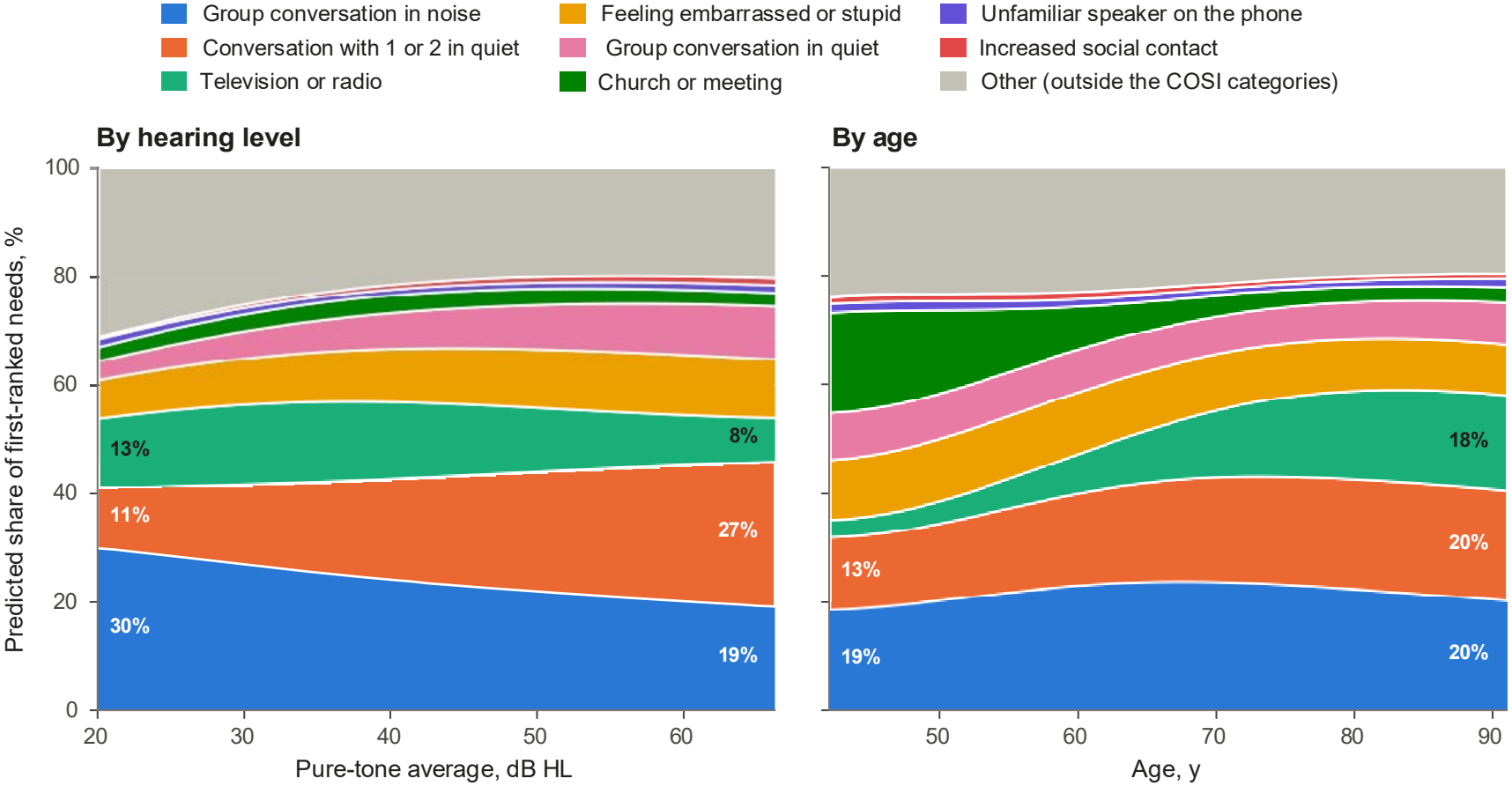
Predicted Composition of First-Ranked Needs Across Hearing Level and Age. Predicted share of each first-ranked need from the multinomial model with age, sex, pure-tone average (PTA), speech-in-noise signal-to-noise ratio (SNR), and interactions of sex with age and PTA, averaged over women and men in proportion to the sample (48.8% female). Left, across PTA, with age at its median and SNR at its expected value given PTA. Right, across age, with PTA and SNR at their medians. Axes span the 2nd to 98th percentiles of the sample. Sex-specific predictions with 95% CIs are shown in eFigures 2 and 3 in Supplement 1.

From age 60 to 80 years (Figure 3; eFigure 3 in Supplement 1), the probability of television or radio increased by 10.6 (95% CI, 9.9 to 11.4) percentage points in women and 7.6 (95% CI, 6.8 to 8.3) in men, and that of church or meeting decreased by 5.7 (95% CI, 5.2 to 6.1) and 5.2 (95% CI, 4.6 to 5.7). At median age and audiometry, women were more likely than men to rank first feeling embarrassed (difference, 2.5 percentage points; 95% CI, 1.9 to 3.1) and unfamiliar speakers on the phone (1.6% vs 0.6%; difference, 0.9; 95% CI, 0.7 to 1.1), and less likely to rank first group conversation in noise (difference, −4.9; 95% CI, −5.6 to −4.1). Sex interactions changed predictions little.

### Sensitivity Analyses

Excluding Other (n = 70,766) gave the same pattern: pseudo-*R*^2^ 0.017 for age and sex, 0.009 for audiometry, and 0.023 for both. When any mention among the first 3 ranks was modelled, audiometry was associated with every need after correction, but the odds ratios per 10 dB of PTA ranged from 0.92 to 1.22 and adding audiometry to age and sex increased the AUC by at most 0.06 (eTable 8 in Supplement 1). In the 49,595 participants with SRT, adding SRT improved fit (χ^2^_24_ = 136.3; P < .001) but not the overall picture (pseudo-R^2^ with age, sex, and audiometry, 0.019). Participants with and without SRT had similar need profiles, PTA (43.2 vs 42.5 dB HL), and age (72.5 vs 71.6 years). Using the mean of both ears or the better ear left fit (pseudo-*R*^2^, 0.019), cross-validated AUC (0.591), and the shifts between 30 and 60 dB HL unchanged (eTables 9 and 10 in Supplement 1).

### Socioeconomic Status

Of 91,224 participants included in this analysis, 2341 (2.6%) had means-tested coverage. They were younger (mean [SD] age, 63.9 [14.3] vs 72.3 [11.7] years) and more often female (55.9% vs 48.6%), with similar PTA (43.3 vs 42.8 dB HL) (eTable 12 in Supplement 1). Coverage status was associated with the first-ranked need after adjustment for age, sex, PTA, and SNR (χ^2^_8_ = 190.8; P < .001). Compared with other patients of the same age, sex, and hearing, those with means-tested coverage less often ranked first group conversation in noise (16.6% vs 22.8%; difference, −6.2 percentage points; 95% CI, −7.8 to −4.7) and church or meeting (1.4% vs 4.7%; difference, −3.3; 95% CI, −3.7 to −2.8), and more often one-to-one conversation in quiet (difference, 3.5; 95% CI, 1.8 to 5.4), feeling embarrassed (1.8; 95% CI, 0.6 to 3.0), group conversation in quiet (1.6; 95% CI, 0.4 to 2.8), and unfamiliar speakers on the phone (0.7; 95% CI, 0.3 to 1.3). Associations were unchanged when patients were compared within the same centre (odds ratios, 0.70 for group conversation in noise and 0.29 for church or meeting), after exact standardisation, and when any mention among the first 3 ranks was considered (eTables 13 and 14 in Supplement 1).

## Discussion

In this nationwide cohort of 91,287 first-time HA candidates, audiometry, age, and sex were all associated with the listening need patients ranked first, but together they barely predicted it. These variables identified the first-ranked need in about 1 in 4 patients, close to always guessing the most common need. Audiometry shifted the average need profile in clinically coherent ways, from noisy group settings toward conversation in quiet as HL worsened, but the diversity of needs was similar at every degree of HL from mild to severe.

These findings support the premise of the COSI: what patients want from rehabilitation cannot be read from their thresholds. ^29,30^ The dissociation was largest for the psychosocial need of not feeling embarrassed, which no combination of audiometry and demographics predicted. This is consistent with evidence that self-reported difficulties depend on personality, expectations, and cognitive factors as well as on hearing sensitivity,^19,20,34,49^ and it means that psychosocial goals will be missed unless patients are asked.

Age and sex carried more information about needs than audiometry. Television and radio became more frequent and church or meeting settings less frequent with age, plausibly reflecting changes in daily activities rather than hearing. Women more often prioritised feeling embarrassed and telephone conversation with unfamiliar speakers, and men group conversation in noise, in line with reports of sex differences in the emotional and social burden of HL. ^35,36^ These differences were modest and argue for asking every patient rather than for sex-specific protocols.

Socioeconomic position also shaped needs. At equal age, sex, and hearing, patients with means-tested coverage gave priority to communication in quiet, telephone use, and the emotional burden of HL, and less often to group and community settings. This pattern, not explained by the centre where patients were seen, may reflect differences in social participation and daily activities rather than in hearing.

One in 5 first-ranked needs did not fit the standard categories, and this proportion was highest in participants with the best audiograms (40% among those with PTA of 15 dB HL or better). The COSI categories were defined in the 1990s in an Australian clinical population^30^ and may not capture the concerns of people seeking help early. Updating the taxonomy is a prerequisite for using COSI data at scale.

For clinical practice, these results argue for systematic use of PROMs alongside audiometry at every degree of HL, ^23–25^ including mild loss, where needs are as diverse as in severe loss.

### Limitations

This study has limitations. First, participants were clients of a single provider who had already sought HAs, so needs of people who do not seek care are not represented. Second, requiring a speech-in-noise result within −10 to +20 dB SNR excluded 63,735 patients and most people with severe or profound HL (920 included), which limits inference for these groups. Third, SRT was missing for 46% of participants, although those with and without SRT were similar. Fourth, needs were classified automatically; agreement with expert review was 93%, misclassification may attenuate associations, and 22.5% of needs fell in the Other category. Fifth, socioeconomic status was captured only by enrolment in means-tested coverage, and education, occupation, and cognition were not available. Sixth, the distribution of needs varied between centres (Cramér V, 0.23), which may reflect local populations or how needs are recorded; associations with health coverage were unchanged within centres. Seventh, the design is cross-sectional and does not address whether addressing patient-reported needs improves outcomes.

## Conclusions

In this nationwide cohort, audiometry, age, and sex shifted the average profile of patient-reported listening needs but did not identify the needs of the individual patient, and needs were as diverse in mild as in severe HL. Routine use of PROMs such as the COSI may help tailor hearing rehabilitation to what each patient wants to achieve.

## Data Availability

Individual participant data are not publicly avail-
able. Data are owned by Amplifon France and were
made available to the authors under an agreement
authorised by the French data protection authority

## Article Information

### Author Contributions (CRediT)

Conceptualization, M.C., P.M., G.W.P., and H.T.-V.; Data curation, M.C. and P.M.; Formal analysis, M.C. and P.M.; Investigation, M.C. and P.M.; Methodology, M.C. and G.W.P.; Resources, P.M.; Software, M.C. and G.W.P.; Supervision, G.W.P. and H.T.-V.; Validation, M.C., P.M., G.W.P., and H.T.-V.; Writing, original draft, M.C. and P.M.; Writing, review and editing, M.C., P.M., G.W.P., and H.T.-V. M.C., P.M., and H.T.-V. confirm that they had full access to all the data in the study. All authors have read and agreed to the published version of the manuscript.

### Data Sharing Statement

See Supplement 2.

### Additional Contributions

We thank the Fondation Pour l’Audition for supporting the project.

