## Supplement 1 for "Patient-Reported Listening Needs, Audiometry, Age, and Sex Among Hearing Aid Candidates in France"

**eMethods 1.** Data Source and Participant Selection **eMethods 2.** Classification of COSI Free-Text Responses **eMethods 3.** Statistical Models

**eMethods 4.** Socioeconomic Analysis

**eFigure 1.** Participant Selection

**eFigure 2.** Predicted Probability of Each First-Ranked Need by Pure-Tone Average, by Sex

**eFigure 3.** Predicted Probability of Each First-Ranked Need by Age, by Sex **eTable 1.** COSI Need Categories and Number of Responses by Rank **eTable 2.** First-Ranked Need by Degree of Hearing Loss (Counts)

**eTable 3.** First-Ranked Need by Sex (Counts)

**eTable 4.** Fit of the Nested Multinomial Models and Likelihood Ratio Tests

**eTable 5.** Cross-Validated Prediction of the First-Ranked Need

**eTable 6.** Differences in Predicted Probabilities of Each First-Ranked Need

**eTable 7.** Heterogeneity of First-Ranked Needs by Degree of Hearing Loss

**eTable 8.** Sensitivity Analysis: Any Mention of Each Need Among the First 3 Ranks

**eTable 9.** Sensitivity Analyses Excluding Other, Including the Speech Reception Threshold, and Using Other PTA Definitions

**eTable 10.** First-Ranked Needs by Availability of the Speech Reception Threshold

**eTable 11.** RECORD Checklist

**eTable 12.** Characteristics and First-Ranked Needs by Health Coverage

**eTable 13.** Differences in First-Ranked Needs Between Coverage Groups Under Successive Adjust-ments

**eTable 14.** Within-Centre and Any-Mention Analyses of Coverage Status

This supplementary material has been provided by the authors to give readers additional informa-tion about their work.

### eMethods 1. Data Source and Participant Selection

Data were extracted from the national database of Amplifon France and covered COSI question-naires completed between September 1, 2020, and December 31, 2022, in 780 audiology centres. The extraction contained 723,255 COSI responses. Entries related to screening procedures were excluded, leaving 453,709 responses from 190,213 patients. We then excluded, in this order, pa-tients aged under 18 or over 99 years (n = 4673), patients without a PTA (n = 8442), patients with a speech-in-noise signal-to-noise ratio (SNR) below −10 or above +20 dB (n = 63,735), patients without a first-ranked COSI need (n = 764), patients who already used hearing aids (n = 7868), patients with asymmetric hearing loss, defined as an interaural PTA difference of 15 dB or more (n

= 13,434),[1] and patients whose records were removed at final data cleaning (n = 10). The final sample included 91,287 patients and 222,701 ranked needs (eFigure 1).

Each patient contributed one questionnaire. Sex was recorded as female or male in the provider database. PTA was computed for the left ear; because the interaural PTA difference was below 15 dB by inclusion, the two ears differed little (mean [SD] absolute interaural difference, 4.8 [3.8] dB; correlation between the left-ear PTA and the mean of both ears, 0.96). The degree of hearing loss was classified from the PTA following the American Speech-Language-Hearing Association categories.[2] The speech reception threshold in quiet (SRT) was missing for 41,692 patients (45.7%).

After exclusion of screening entries 453,709 responses from 190,213 patients

COSI extraction, Sept 2020 to Dec 2022 723,255 responses

Analysed sample

91,287 patients, 222,701 ranked needs

(91,287 first, 88,026 second, 43,388 third)

Excluded (n = 98,926 patients) Age *<*18 or *>*99 y: 4673

No PTA: 8442

SNR *< −*10 or *>* +20 dB: 63,735

No first-ranked need: 764 Previous hearing aid use: 7868 Asymmetric hearing loss: 13,434 Removed at data cleaning: 10

eFigure 1: Participant Selection. Exclusions were applied in the order listed. Abbreviations: COSI, Client Oriented Scale of Improvement; PTA, pure-tone average; SNR, signal-to-noise ratio.

### eMethods 2. Classification of COSI Free-Text Responses

In the first part of the COSI, patients describe in their own words up to 5 situations in which they want to hear better, ranked by importance. To analyse these responses at scale, we classified them into the 16 standard categories of Dillon et al[3] (eTable 1) with CamemBERT, a transformer language model pretrained on French text.[4, 5]

A random sample of 1% of responses (7232) was labelled by an expert audiologist (P.M.). After removal of exact and near duplicates,[6] responses were tokenised and a classification layer was added to the pretrained model, which was fine-tuned for 3 to 5 epochs with the AdamW optimiser and cross-entropy loss. The fine-tuned model was then applied to all remaining responses. In an independent random sample of 3% of classified responses (21,427), reviewed by expert audiologists, 93% were assigned to the correct category.

Of 302,204 responses classified by the model, 27,121 were screening entries (excluded from the

Women	Men
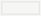
 95% CI

**Group conversation in noise**

35

30

25

20

15

**Conversation with 1 or 2 in quiet**

30

25

20

15

10

**Television or radio**

16

14

12

10

8

6

**Feeling embarrassed or stupid**

Predicted probability of first-ranked need, %

**Group conversation in quiet**

**Church or meeting**

12	10

10	^8^

_8_	6

4

6

4.0

3.5

3.0

2.5

2.0

3.0

2.5

2.0

1.5

**Unfamiliar speaker on the phone**

2.0

1.5

1.0

**Increased social contact**

**Other**

30

25

1.0

0.5	20

0.5

20	30	40	50	60	70

20	30	40	50	60	70

20	30	40	50	60	70

Pure-tone average, dB HL

eFigure 2: Predicted Probability of Each First-Ranked Need by Pure-Tone Average, by Sex. Predic-tions from the multinomial model with age, sex, pure-tone average (PTA), speech-in-noise signal-to-noise ratio (SNR), and interactions of sex with age and PTA, with age at its median and SNR at its expected value given PTA. Shaded areas show 95% CIs from 1000 draws of the model coefficients. The vertical axis differs between panels. The PTA axis spans the 2nd to 98th percentiles of the sample.

Women	Men
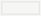
 95% CI

**Group conversation in noise**

26

24

**Conversation with 1 or 2 in quiet**

24

22

20

**Television or radio**

20

15

22	18

10

20	16

_18_	14	5

_16_	12

**Feeling embarrassed or stupid**

Predicted probability of first-ranked need, %

14

12

10

8

**Group conversation in quiet**

10

9

8

7

6

**Church or meeting**

20

15

10

5

2.5

2.0

1.5

1.0

0.5

**Unfamiliar speaker on the phone**

40	50	60	70	80	90

2.00

1.75

1.50

1.25

1.00

0.75

0.50

**Increased social contact**

40	50	60	70	80	90

**Other**

26

24

22

20

18

40	50	60	70	80	90

Age, y

eFigure 3: Predicted Probability of Each First-Ranked Need by Age, by Sex. Same model as in eFigure 2, with PTA and SNR at their medians. Shaded areas show 95% CIs. The vertical axis differs between panels. The age axis spans the 2nd to 98th percentiles of the sample.

study) and 71,961 were assigned to Other. The model assigned almost no responses to the least frequent categories: conversation with 1 or 2 in noise (10 responses), familiar speaker on the phone (3), hearing traffic (3), hearing the phone ring from another room (1), hearing the doorbell or a knock (1), feeling left out (0), and feeling upset or angry (0). In the analysed sample, needs therefore fell into 8 standard categories and Other (eTable 1); responses describing the rare situations were classified in neighbouring categories or in Other.

### eMethods 3. Statistical Models

Let *Y_i_* ∈ {0*,* 1*, . . . ,* 8} be the first-ranked need of patient *i*, with 0 = Other as reference. The multinomial logistic model is

log *P* (*Yi* = *k*) = *β*	+ *f* (age ) + *γ* female + *g* (PTA ) + *h* (SNR )*,	k* = 1*, . . . ,* 8*,*

*P* (*Y_i_* = 0)

0*k	k	i	k*

*i	k	i	k*	*i*

where *f_k_* and *g_k_* are natural cubic regression splines with 4 degrees of freedom and *h_k_* a natural cubic spline with 3 degrees of freedom. The nested models were M0 (age and sex), M1 (PTA and SNR), M2 (all 4 predictors), and M3 (M2 plus interactions of sex with the age spline and with linear PTA). Models were fitted by maximum likelihood (BFGS) in Python 3.12 with statsmodels 0.14.

**Model comparison.** Blocks of predictors were tested with likelihood ratio tests. The McFadden pseudo-*R*^2^ is 1−*ℓ*_model_*/ℓ*_null_, where *ℓ* denotes the log-likelihood and the null model contains intercepts only.[7] The share of the full-model improvement attributable to a block alone is the drop in log-likelihood when that block is removed from M2, divided by the improvement of M2 over the null model.

**Cross-validation.** Models M0, M1, and M2 were refitted in each of 5 stratified folds and evaluated on the held-out fold. We report the multiclass log-loss, the accuracy of the most probable category, and the macro average of one-vs-rest areas under the receiver operating characteristic curve (AUC), computed on the pooled out-of-fold predictions with scikit-learn 1.7.

**Predicted probabilities.** Predicted probabilities were computed from M3 on grids of PTA (2nd to 98th percentile) and age (2nd to 98th percentile), separately by sex. On the PTA grid, age was set to its median and SNR to its value predicted from PTA by linear regression; on the age grid, PTA and SNR were set to their medians. Confidence intervals were the 2.5th and 97.5th percentiles over 1000 draws of the coefficient vector from a multivariate normal distribution centred at the estimates, with the inverse observed information as covariance.

**Heterogeneity.** For a degree of hearing loss with need proportions *p*_1_*, . . . , p_K_*, the normalised entropy is *H* = − Σ*k p_k_* log *p_k_/* log *K*. Confidence intervals were obtained from 2000 multinomial bootstrap samples of the observed counts. Severe and profound hearing loss were merged.

**Sensitivity analyses.** (1) The multinomial models were refitted excluding Other. (2) For each need, a logistic regression modelled any mention among the first 3 ranks, with age (spline), sex, SNR (spline), and linear PTA; the audiometry block was tested by likelihood ratio test and *P* values were corrected with the Benjamini-Hochberg procedure.[8] (3) The models were refitted with an SRT spline (3 degrees of freedom) in patients with SRT available. (4) The models were refitted with the PTA of the left ear replaced by the mean of both ears and by the better ear (lower PTA), recovered from the hearing test records of all 91,287 patients; fit, 5-fold cross-validated macro AUC, and the predicted change in each need from a PTA of 30 to 60 dB HL (age and SNR at their medians, averaged over sex) were compared.

### eMethods 4. Socioeconomic Analysis

Enrolment in the means-tested complementary health coverage (Complémentaire santé solidaire, formerly CMU-C) and in the state medical aid scheme (Aide médicale de l’État, AME) was recorded in the provider database. The extraction contained 718,033 questionnaire records from 297,304 patients; coverage flags were consistent across records of the same patient. Patients enrolled in the means-tested coverage, with or without AME and whatever their contracted insurance network, formed the means-tested group (n = 9335); patients enrolled in AME only were excluded (n = 177); all other patients formed the comparison group (n = 287,792). Linkage to the analysis sample by patient identifier succeeded for 91,257 of 91,287 participants; after exclusion of 33 patients with AME only, 91,224 participants were analysed (2341 with means-tested coverage).

Coverage status was added to the multinomial model of eMethods 3 under 3 adjustments: none; age (spline) and sex; and age, sex, PTA, and SNR (splines). The likelihood ratio test for coverage had 8 degrees of freedom. Standardised probabilities were obtained by g-computation: predicted probabilities averaged over all participants with coverage set to each value, with 95% intervals from 1000 draws of the coefficients. To separate patient and centre effects, per-need logistic regressions included, besides age, sex, PTA, SNR, and coverage, the centre means of these variables (Mundlak approach), so that the coverage coefficient compares patients within the same centre; SEs were clustered by centre.[9] In a sensitivity analysis, the comparison group was reweighted to the distri-bution of the means-tested group over strata of 5-year age band, sex, and degree of hearing loss (all means-tested patients fell in strata containing comparison patients), with 95% CIs from 500 bootstrap samples. Finally, any mention of each need among the first 3 ranks was modelled by logistic regression with SEs clustered by centre. *P* values across needs were corrected with the Benjamini-Hochberg procedure.[8]

eTable 1: COSI Need Categories and Number of Responses by Rank

No.	Category (Dillon et al[3])	Original sample, %^a^ Rank 1	Rank 2	Rank 3

| 1 Conversation with 1 or 2 in quiet | | 47.4 | 17,335 | 8779 | 2964 |
| --- | --- | --- | --- | --- | --- |
| 2 Conversation with 1 or 2 in noise | | 24.1 |  | not assigned^b^ |  |
| 3 | Conversation with group in quiet | 31.9 | 6592 2850 1025 | | |
| 4 Conversation with group in noise | | 23.5 | 20,711 | 16,934 | 6275 |
| 5 Television or radio at normal volume | | 74.8 | 10,929 | 26,551 | 12,222 |
| 6 | Familiar speaker on the phone | 10.9 |  | not assigned |  |
| 7 Unfamiliar speaker on the phone | | 5.0 | 1271 | 2990 | 3257 |
| 8 Hear phone ring from another room | | 9.3 |  | not assigned |  |
| 9 Hear front doorbell or knock | | 1.8 |  | not assigned |  |
| 10 | Hear traffic | 1.5 |  | not assigned |  |
| 11 Increased social contact | | 1.8 | 863 | 1021 | 585 |
| 12 Feel embarrassed or stupid | | 2.4 | 8902 | 5558 | 2173 |
| 13 Feel left out | | 0.4 |  | not assigned |  |
| 14 | Feel upset or angry | 0.6 |  | not assigned |  |
| 15 Church or meeting | | 19.8 | 4163 | 3057 | 1305 |
| 16 Other | | 21.2 | 20,521 | 20,286 | 13,582 |
| No response at this rank | |  | 0 | 3261 | 47,899 |
| Total | |  | 91,287 | 91,287 | 91,287 |

a Percentage of patients mentioning the category at the initial appointment in the original Aus-tralian sample of Dillon et al.[3]

b Categories assigned to at most 10 of 302,204 responses by the classifier and to none in the analysed sample (eMethods 2).

eTable 2: First-Ranked Need by Degree of Hearing Loss (Counts)

| First-ranked need | *≤*15 dB HL | Slight | Mild | Moderate | Mod. severe | Severe | Profound |
| --- | --- | --- | --- | --- | --- | --- | --- |
| Conversation with 1 or 2 in quiet | 50 | 494 | 5375 | 8486 | 2666 | 253 | 11 |
| Group conversation in quiet | 28 | 198 | 2060 | 3182 | 1030 | 94 | 0 |
| Group conversation in noise | 184 | 1284 | 8438 | 8645 | 2011 | 146 | 3 |
| Television or radio | 41 | 427 | 4234 | 5138 | 1026 | 61 | 2 |
| Unfamiliar speaker on the phone | 14 | 84 | 469 | 501 | 184 | 19 | 0 |
| Increased social contact | 3 | 22 | 262 | 430 | 130 | 16 | 0 |
| Feeling embarrassed or stupid | 48 | 363 | 3115 | 4239 | 1056 | 80 | 1 |
| Church or meeting | 32 | 273 | 1832 | 1674 | 322 | 28 | 2 |
| Other | 267 | 1452 | 8139 | 8454 | 2005 | 197 | 7 |
| Total | 667 | 4597 | 33,924 | 40,749 | 10,430 | 894 | 26 |

Degree of hearing loss by American Speech-Language-Hearing Association categories.[2] *χ*^2^ = 2039.5 with severe

40

and profound merged; Cramér V = 0.07.

eTable 3: First-Ranked Need by Sex (Counts)

| First-ranked need | Female | Male | Total |
| --- | --- | --- | --- |
| Conversation with 1 or 2 in quiet | 8023 | 9312 | 17,335 |
| Group conversation in quiet | 3414 | 3178 | 6592 |
| Group conversation in noise | 9121 | 11,590 | 20,711 |
| Television or radio | 5575 | 5354 | 10,929 |
| Unfamiliar speaker on the phone | 873 | 398 | 1271 |
| Increased social contact | 427 | 436 | 863 |
| Feeling embarrassed or stupid | 4843 | 4059 | 8902 |
| Church or meeting | 1893 | 2270 | 4163 |
| Other | 10,356 | 10,165 | 20,521 |
| Total | 44,525 | 46,762 | 91,287 |

eTable 4: Fit of the Nested Multinomial Models and Likelihood Ratio Tests

Model	Parameters	Log-likelihood	AIC	BIC	McFadden *R*^2^

| M0: age, sex | 48 | *−*171*,* 423*.*9 | 342,943.8 | 343,396.0 | 0.0131 |
| --- | --- | --- | --- | --- | --- |
| M1: PTA, SNR | 64 | *−*172*,* 310*.*0 | 344,747.9 | 345,350.9 | 0.0080 |
| M2: age, sex, PTA, SNR | 104 | *−*170*,* 443*.*7 | 341,063.4 | 341,892.6 | 0.0188 |
| M3: M2 + sex interactions | 144 | *−*170*,* 362*.*5 | 340,980.9 | 342,186.9 | 0.0192 |
| Likelihood ratio test |  | *χ*2 | df | *P* |  |
| Audiometry given age and sex (M2 vs M0) |  | 1960.3 | 56 | *<*.001 |  |
| Age and sex given audiometry (M2 vs M1) |  | 3732.5 | 40 | *<*.001 |  |
| Sex given age and audiometry |  | 590.8 | 8 | *<*.001 |  |
| Sex interactions (M3 vs M2) |  | 162.5 | 40 | *<*.001 |  |

Improvement in log-likelihood over the null model: age and sex, 2278.4; audiometry, 1392.4; both, 3258.6. Share of the improvement of M2 attributable to age and sex only, 57.3%; to audiometry only, 30.1%; shared, 12.6%.

Abbreviations: AIC, Akaike information criterion; BIC, Bayesian information criterion; PTA, pure-tone average; SNR, signal-to-noise ratio.

eTable 5: Cross-Validated Prediction of the First-Ranked Need

Model

|  | Prevalence only | Age and sex | Audiometry^a^ | Age, sex, and audiometry |
| --- | --- | --- | --- | --- |
| *Overall performance*  McFadden pseudo-*R*^2^ | 0 | 0.013 | 0.008 | 0.019 |
| Log-loss | 1.903 | 1.878 | 1.888 | 1.868 |
| Accuracy, % | 22.7 | 24.9 | 24.5 | 25.4 |
| Macro AUC | 0.50 | 0.57 | 0.55 | 0.59 |
| *AUC for each need (one vs rest)* | | | | |
| Group conversation in noise | 0.50 | 0.55 | 0.54 | 0.56 |
| Conversation with 1 or 2 in quiet | 0.50 | 0.56 | 0.58 | 0.59 |
| Television or radio | 0.50 | 0.59 | 0.54 | 0.61 |
| Feeling embarrassed or stupid | 0.50 | 0.53 | 0.52 | 0.55 |
| Group conversation in quiet | 0.50 | 0.54 | 0.57 | 0.58 |
| Church or meeting | 0.50 | 0.68 | 0.58 | 0.68 |
| Unfamiliar speaker on the phone | 0.50 | 0.62 | 0.52 | 0.62 |
| Increased social contact | 0.50 | 0.50 | 0.56 | 0.56 |
| Other | 0.50 | 0.54 | 0.55 | 0.56 |

Multinomial logistic regression, 5-fold stratified cross-validation, n = 91,287. Pseudo-*R*^2^ is computed on the full sample. AUC of 0.50 indicates chance. Abbreviation: AUC, area under the receiver operating characteristic curve.

a Pure-tone average and speech-in-noise signal-to-noise ratio.

eTable 6: Differences in Predicted Probabilities of Each First-Ranked Need

PTA 30 to 60 dB HL	Age 60 to 80 y	Male to female

| First-ranked need | Women | Men |  | Women | Men |  | At median |
| --- | --- | --- | --- | --- | --- | --- | --- |
| Conversation with 1 or 2 in quiet | 10.7 (9.5 to 12.1) | 9.9 (8.9 to 11.2) |  | 1.8 (1.0 to 2.8) | 4.5 (3.6 to 5.4) |  | *−*2*.*0 (*−*2*.*8 to *−*1*.*3) |
| Group conversation in quiet | 4.4 (3.6 to 5.3) | 4.3 (3.5 to 5.0) |  | *−*0*.*5 (*−*1*.*2 to 0.1) | *−*1*.*1 (*−*1*.*7 to *−*0*.*6) |  | 1.2 (0.7 to 1.6) |
| Group conversation in noise | *−*6*.*0 (*−*7*.*3 to *−*4*.*8) | *−*7*.*5 (*−*8*.*8 to *−*6*.*4) |  | *−*0*.*8 (*−*1*.*7 to 0.1) | *−*0*.*5 (*−*1*.*4 to 0.5) |  | *−*4*.*9 (*−*5*.*6 to *−*4*.*1) |
| Television or radio | *−*7*.*6 (*−*8*.*7 to *−*6*.*6) | *−*3*.*4 (*−*4*.*4 to *−*2*.*5) |  | 10.6 (9.9 to 11.4) | 7.6 (6.8 to 8.3) |  | 0.7 (*−*0*.*0 to 1.3) |
| Unfamiliar speaker on the phone | *−*0*.*1 (*−*0*.*4 to 0.3) | 0.2 (0.0 to 0.5) |  | *−*0*.*3 (*−*0*.*6 to *−*0*.*0) | *−*0*.*2 (*−*0*.*3 to 0.0) |  | 0.9 (0.7 to 1.1) |
| Increased social contact | 0.7 (0.4 to 1.0) | 0.6 (0.3 to 0.9) |  | *−*0*.*5 (*−*0*.*8 to *−*0*.*2) | *−*0*.*1 (*−*0*.*3 to 0.1) |  | 0.1 (*−*0*.*1 to 0.3) |
| Feeling embarrassed or stupid | 2.7 (1.7 to 3.7) | 2.5 (1.6 to 3.3) |  | *−*2*.*1 (*−*2*.*9 to *−*1*.*3) | *−*1*.*8 (*−*2*.*4 to *−*1*.*1) |  | 2.5 (1.9 to 3.1) |
| Church or meeting | *−*0*.*4 (*−*0*.*7 to *−*0*.*0) | *−*0*.*5 (*−*0*.*9 to *−*0*.*1) |  | *−*5*.*7 (*−*6*.*1 to *−*5*.*2) | *−*5*.*2 (*−*5*.*7 to *−*4*.*6) |  | *−*1*.*1 (*−*1*.*4 to *−*0*.*8) |
| Other | *−*4*.*6 (*−*5*.*9 to *−*3*.*2) | *−*6*.*0 (*−*7*.*1 to *−*4*.*8) |  | *−*2*.*6 (*−*3*.*6 to *−*1*.*7) | *−*3*.*2 (*−*4*.*1 to *−*2*.*4) |  | 2.7 (1.9 to 3.4) |

Differences in percentage points (95% CI) from model M3 (eMethods 3); other covariates at their median, and for the PTA contrast, SNR at its expected value given PTA. Confidence intervals from 1000 draws of the model coefficients.

eTable 7: Heterogeneity of First-Ranked Needs by Degree of Hearing Loss

|  | | Including Other |  |  | Excluding Other |
| --- | --- | --- | --- | --- | --- |
| Degree of hearing loss | No. | Entropy (95% CI) |  | No. | Entropy (95% CI) |
| PTA *≤*15 dB HL | 667 | 0.756 (0.720 to 0.784) |  | 400 | 0.792 (0.746 to 0.827) |
| Slight | 4597 | 0.811 (0.801 to 0.821) |  | 3145 | 0.815 (0.801 to 0.827) |
| Mild | 33,924 | 0.857 (0.854 to 0.860) |  | 25,785 | 0.843 (0.840 to 0.847) |
| Moderate | 40,749 | 0.870 (0.867 to 0.872) |  | 32,295 | 0.850 (0.846 to 0.853) |
| Moderately severe | 10,430 | 0.867 (0.861 to 0.872) |  | 8425 | 0.843 (0.835 to 0.850) |
| Severe or profound | 920 | 0.856 (0.833 to 0.873) |  | 716 | 0.835 (0.804 to 0.859) |

Normalised Shannon entropy of the first-ranked need distribution (0, all patients report the same need; 1, needs equally distributed), 95% CI from 2000 multinomial bootstrap samples.

eTable 8: Sensitivity Analysis: Any Mention of Each Need Among the First 3 Ranks

| Need | Prevalence, % | OR per 10 dB PTA (95% CI) | OR female | AUC age, sex | AUC full | Corrected *P* ^a^ |
| --- | --- | --- | --- | --- | --- | --- |
| Television or radio | 54.0 | 1.10 (1.08 to 1.12) | 1.04 | 0.570 | 0.575 | *<*.001 |
| Group conversation in noise | 46.0 | 0.92 (0.91 to 0.93) | 0.78 | 0.550 | 0.557 | *<*.001 |
| Conversation with 1 or 2 in quiet | 30.4 | 1.16 (1.14 to 1.18) | 0.87 | 0.558 | 0.579 | *<*.001 |
| Feeling embarrassed or stupid | 17.9 | 1.08 (1.06 to 1.10) | 1.26 | 0.533 | 0.545 | *<*.001 |
| Group conversation in quiet | 11.2 | 1.15 (1.12 to 1.17) | 1.17 | 0.539 | 0.574 | *<*.001 |
| Church or meeting | 9.0 | 1.08 (1.05 to 1.11) | 0.90 | 0.651 | 0.653 | *<*.001 |
| Unfamiliar speaker on the phone | 8.2 | 1.08 (1.05 to 1.11) | 1.78 | 0.596 | 0.607 | *<*.001 |
| Increased social contact | 2.6 | 1.22 (1.16 to 1.27) | 1.11 | 0.519 | 0.576 | *<*.001 |

One logistic regression per need with age (spline), sex, SNR (spline), and linear PTA. AUCs are in sample. Abbreviations: AUC, area under the receiver operating characteristic curve; OR, odds ratio; PTA, pure-tone average; SNR, signal-to-noise ratio.

a Likelihood ratio test of the audiometry block (PTA and SNR), Benjamini-Hochberg corrected across needs.

eTable 9: Sensitivity Analyses Excluding Other, Including the Speech Reception Threshold, and Using Other PTA Definitions

McFadden pseudo-*R*^2^

| Analysis | Age, sex | Audiometry | Age, sex, audiometry |
| --- | --- | --- | --- |
| Main analysis (n = 91,287; PTA, SNR) | 0.013 | 0.008 | 0.019 |
| Excluding Other (n = 70,766; PTA, SNR) | 0.017 | 0.009 | 0.023 |
| Patients with SRT (n = 49,595; PTA, SNR, SRT) | 0.013 | 0.009 | 0.019 |
| PTA, mean of both ears (n = 91,287) | 0.013 | 0.009 | 0.019 |
| PTA, better ear (n = 91,287) | 0.013 | 0.009 | 0.019 |

56

|  | Left ear (main) | Mean of both ears | Better ear |
| --- | --- | --- | --- |
| Audiometry given age and sex, *χ*^2^ | 1960.3 | 2122.9 | 2110.4 |
| Cross-validated AUC, age and sex | 0.568 | 0.568 | 0.568 |
| Cross-validated AUC, audiometry | 0.552 | 0.555 | 0.555 |
| Cross-validated AUC, age, sex, audiometry | 0.590 | 0.591 | 0.591 |
| Change from PTA 30 to 60 dB HL, percentage points | | | |
| Conversation with 1 or 2 in quiet | 8.0 | 9.1 | 8.7 |
| Group conversation in quiet | 2.9 | 3.3 | 3.1 |
| Feeling embarrassed or stupid | 2.3 | 2.2 | 1.8 |
| Increased social contact | 0.5 | 0.6 | 0.6 |
| Unfamiliar speaker on the phone | 0.1 | 0.2 | 0.3 |
| Church or meeting | 0.0 | *−*0*.*1 | *−*0*.*3 |
| Television or radio | *−*3*.*8 | *−*4*.*0 | *−*4*.*7 |
| Group conversation in noise | *−*6*.*3 | *−*7*.*2 | *−*6*.*5 |
| Other | *−*3*.*8 | *−*4*.*2 | *−*3*.*1 |

Excluding Other: audiometry given age and sex, *χ*^2^ = 1625.1, *P < .*001. Patients with SRT: audiometry (PTA,

SNR, SRT) given age and sex,

49

2 = 1234.5,

2 = 136.3,

001.

*χ*80

*P < .*001; SRT given age, sex, PTA, and SNR, *χ*_24_

*P < .*

PTA definitions: all *P < .*001; changes from 30 to 60 dB HL from the model with age, sex, and audiometry, with age and SNR at their medians and averaged over sex. Abbreviations: AUC, macro one-vs-rest area under the receiver operating characteristic curve; PTA, pure-tone average; SNR, signal-to-noise ratio; SRT, speech reception threshold.

eTable 10: First-Ranked Needs by Availability of the Speech Reception Threshold

|  | SRT available (n = 49,595) | SRT missing (n = 41,692) |
| --- | --- | --- |
| Group conversation in noise, % | 22.4 | 23.0 |
| Conversation with 1 or 2 in quiet, % | 20.1 | 17.7 |
| Television or radio, % | 11.9 | 12.1 |
| Feeling embarrassed or stupid, % | 10.0 | 9.5 |
| Group conversation in quiet, % | 6.5 | 8.1 |
| Church or meeting, % | 4.3 | 4.9 |
| Unfamiliar speaker on the phone, % | 1.4 | 1.4 |
| Increased social contact, % | 0.9 | 1.0 |
| Other, % | 22.6 | 22.3 |
| PTA, mean, dB HL | 43.2 | 42.5 |
| Age, mean, y | 72.5 | 71.6 |

eTable 11: RECORD Checklist

Section	Item	Recommendation (STROBE and RECORD)	Location

Title and abstract	1	Study design, type of data and database, geographic region

and time frame

Title, Abstract

Background	2	Scientific background and rationale	Introduction

Objectives	3	Objectives and hypotheses	Introduction

Study design	4	Key elements of study design	Methods

Setting	5	Setting, locations, dates	Methods

Participants	6	Eligibility criteria, selection algorithm (RECORD 6.1 to

6.3)

Variables	7	Outcomes, exposures, classification algorithm (RECORD

7.1)

Methods; eMethods 1; eFigure 1 Methods; eMethods 2

Data sources	8	Sources and methods of measurement	Methods

Bias	9	Efforts to address bias	Methods;	Limita-tions

Study size	10	How the study size was arrived at	eFigure 1

Quantitative variables	11	Handling of quantitative variables	Methods; eMethods 3

Statistical methods	12	Methods, subgroups, missing data, sensitivity analyses	Methods; eMethods

3

Data access and clean-ing

12.1

to 12.2

Access to the database, data cleaning	Methods; eMethods 1

Linkage	12.3	Data linkage	Methods; eMethods 4

Participants	13	Numbers at each stage, flow diagram (RECORD 13.1)	Results; eFigure 1 Descriptive data	14	Characteristics, missing data	Table 1; Methods

Outcome data	15	Outcome events	Table 1; Figure 1;

eTables 1 to 3

Main results	16	Estimates and precision	Results;	Figures 2 and 3; eTables 4 to 6;

eFigures 2 and 3

Other analyses	17	Subgroups and sensitivity analyses	Results; eTables 7 to 10 and 12 to 14

Key results	18	Summary of key results	Discussion

Limitations	19	Limitations, misclassification, missing data (RECORD

19.1)

Limitations

Interpretation	20	Cautious interpretation	Discussion

| Generalisability | 21 | External validity | Limitations |
| --- | --- | --- | --- |
| Funding | 22 | Sources of funding and role of funders | Article Information |
| Accessibility | 22.1 | Access to protocol, data, and code | Methods; Supple- |
|  |  |  | ment 2 |

eTable 12: Characteristics and First-Ranked Needs by Health Coverage

|  | Means-tested coverage (n = 2341) | Other patients (n = 88,883) |
| --- | --- | --- |
| Age, mean (SD), y | 63.9 (14.3) | 72.3 (11.7) |
| 18 to 45 y, % | 10.5 | 2.6 |
| 46 to 60 y, % | 26.0 | 11.4 |
| 61 to 75 y, % | 43.5 | 44.3 |
| 76 to 99 y, % | 20.1 | 41.6 |
| Female, % | 55.9 | 48.6 |
| PTA, mean (SD), dB HL | 43.3 (12.6) | 42.8 (11.2) |
| SNR, mean (SD), dB | 4.8 (4.0) | 4.2 (3.7) |
| First-ranked need, No. (%) | | |
| Group conversation in noise | 386 (16.5) | 20,310 (22.9) |
| Conversation with 1 or 2 in quiet | 499 (21.3) | 16,827 (18.9) |
| Television or radio | 236 (10.1) | 10,687 (12.0) |
| Feeling embarrassed or stupid | 288 (12.3) | 8608 (9.7) |
| Group conversation in quiet | 221 (9.4) | 6365 (7.2) |
| Church or meeting | 50 (2.1) | 4112 (4.6) |
| Unfamiliar speaker on the phone | 55 (2.3) | 1214 (1.4) |
| Increased social contact | 27 (1.2) | 835 (0.9) |
| Other | 579 (24.7) | 19,925 (22.4) |

Unadjusted comparison of first-ranked needs: *χ*^2^ = 140.6, *P < .*001, Cramér V = 0.04. Abbreviations: PTA, pure-tone average; SNR, signal-to-noise ratio.

8

eTable 13: Differences in First-Ranked Needs Between Coverage Groups Under Successive Adjust-ments

Standardised difference, means-tested minus other, percentage points (95% CI)

| First-ranked need | Unadjusted | Age and sex | Age, sex, PTA, and SNR |
| --- | --- | --- | --- |
| Group conversation in noise | −6*.*4 (−7*.*9 to −4*.*8) | −6*.*8 (−8*.*3 to −5*.*4) | −6*.*2 (−7*.*8 to −4*.*7) |
| Conversation with 1 or 2 in quiet | 2.4 (0.8 to 4.0) | 4.8 (3.1 to 6.6) | 3.5 (1.8 to 5.4) |
| Television or radio | −2*.*0 (−3*.*1 to −0*.*7) | 0.5 (−1*.*0 to 1.8) | 1.2 (−0*.*2 to 2.8) |
| Feeling embarrassed or stupid | 2.6 (1.4 to 4.0) | 2.0 (0.7 to 3.4) | 1.8 (0.6 to 3.0) |
| Group conversation in quiet | 2.2 (1.1 to 3.4) | 2.2 (1.1 to 3.6) | 1.6 (0.4 to 2.8) |
| Church or meeting | −2*.*5 (−3*.*0 to −1*.*8) | −3*.*3 (−3*.*7 to −2*.*9) | −3*.*3 (−3*.*7 to −2*.*8) |
| Unfamiliar speaker on the phone | 1.0 (0.4 to 1.6) | 0.7 (0.2 to 1.4) | 0.7 (0.3 to 1.3) |
| Increased social contact | 0.2 (−0*.*2 to 0.7) | 0.2 (−0*.*2 to 0.6) | 0.1 (−0*.*3 to 0.5) |
| Other | 2.4 (0.6 to 4.2) | −0*.*2 (−1*.*8 to 1.4) | 0.7 (−1*.*0 to 2.3) |
| Likelihood ratio test, *χ*^2^ | 146.8 | 226.4 | 190.8 |

8

Differences from multinomial models by g-computation (eMethods 4); all likelihood ratio tests *P < .*001. Television or radio and Other differ in unadjusted comparisons only, because of the younger age of the means-tested group.

eTable 14: Within-Centre and Any-Mention Analyses of Coverage Status

|  | First-ranked need, OR (95% CI)a | Exact standardisationb | Any mention, ranks 1 to 3c |
| --- | --- | --- | --- |
| First-ranked need | All patients Within centre | Difference, pp (95% CI) | OR (95% CI) |
| Group conversation in noise | 0.69 (0.62 to 0.77) 0.70 (0.63 to 0.79) | −5*.*8 (−7*.*4 to −4*.*3) | 0.73 (0.66 to 0.80) |
| Conversation with 1 or 2 in quiet | 1.26 (1.14 to 1.39) 1.22 (1.10 to 1.36) | 4.0 (2.2 to 5.7) | 1.16 (1.03 to 1.29) |
| Television or radio | 1.13 (0.98 to 1.30) 1.12 (0.99 to 1.28) | 0.8 (−0*.*4 to 2.0) | 1.08 (0.98 to 1.20) |
| Feeling embarrassed or stupid | 1.23 (1.09 to 1.40) 1.25 (1.11 to 1.41) | 2.3 (1.0 to 3.7) | 1.15 (1.02 to 1.30) |
| Group conversation in quiet | 1.27 (1.10 to 1.46) 1.28 (1.10 to 1.47) | 2.1 (0.8 to 3.2) | 1.21 (1.05 to 1.40) |
| Church or meeting | 0.28 (0.21 to 0.38) 0.29 (0.22 to 0.39) | −5*.*0 (−5*.*7 to −4*.*4) | 0.33 (0.27 to 0.40) |
| Unfamiliar speaker on the phone | 1.58 (1.19 to 2.08) 1.60 (1.21 to 2.12) | 0.9 (0.3 to 1.5) | 1.23 (1.06 to 1.44) |
| Increased social contact | 1.12 (0.76 to 1.65) 1.14 (0.77 to 1.69) | 0.2 (−0*.*2 to 0.7) | 0.81 (0.61 to 1.08) |
| Other | 1.06 (0.97 to 1.17) 1.06 (0.96 to 1.17) | 0.7 (−1*.*2 to 2.6) |  |

Abbreviations: OR, odds ratio for means-tested coverage vs other patients; pp, percentage points.

a Logistic regression per need adjusted for age, sex, PTA, and SNR; within centre, with centre means of all covariates added and SEs clustered by centre. The 694 centres differed in their need mix (Cramér V, 0.23); 461 saw at least 1 patient with means-tested coverage.

b Comparison group reweighted to the means-tested group over 5-year age band, sex, and degree of hearing loss.

c Adjusted for age, sex, PTA, and SNR, SEs clustered by centre. All associations with corrected *P < .*05 except television or radio and increased social contact.

[5] Devlin J, Chang MW, Lee K, Toutanova K. Bert: Pre-training of deep bidirectional transformers for language understanding. arXiv preprint arXiv:181004805. 2018.
[6] Lee K, Ippolito D, Nystrom A, Zhang C, Eck D, Callison-Burch C, et al. Deduplicating training data makes language models better. arXiv preprint arXiv:210706499. 2021.
[7] McFadden D. Conditional logit analysis of qualitative choice behavior. In: Zarembka P, editor. Frontiers in Econometrics. New York: Academic Press; 1974. p. 105-42.
[8] Benjamini Y, Hochberg Y. Controlling the false discovery rate: a practical and powerful ap-proach to multiple testing. Journal of the Royal Statistical Society: Series B (Methodological). 1995;57(1):289-300.
[9] Mundlak Y. On the pooling of time series and cross section data. Econometrica. 1978;46(1):69-85.

### Supplement 2. Data Sharing Statement

Data available	No. Individual participant data are not publicly avail-able. Data are owned by Amplifon France and were made available to the authors under an agreement authorised by the French data protection authority (Commission Nationale de l’Informatique et des Lib-ertés).

Additional documents	Analysis code ([https://github.com/mcampi111/](https://github.com/mcampi111/COSI)

[COSI](https://github.com/mcampi111/COSI)).

Data available to	Researchers with a methodologically sound proposal, subject to approval by Amplifon France and compli-ance with French data protection regulations.

Mechanism	Requests to the corresponding author.
